# Predicting local recurrence after SBRT in patients with early-stage non-small cell lung cancer using pre-treatment radiomics, delta radiomics and dosiomics

**DOI:** 10.64898/2026.12.21.26371144

**Authors:** Apurva Singh, Alexander J. Allen, Yufeng Cao, Muhammad A. Hamza, Sang-Bo Oh, Sarayu Valluri, Hua-Ren R. Cherng, James W. Assif, Zaker H. Rana, Lei Ren

## Abstract

**Background and purpose:** Local recurrence after stereotactic body radiotherapy for early-stage non-small cell lung cancer is difficult to predict and distinguish from post-radiation imaging changes. We evaluated whether baseline computed tomography radiomics, early post-treatment changes, spatial dose characteristics and clinical factors provide complementary information for recurrence prediction.

**Materials and Methods:** This study included 132 patients with T1–T3N0 non-small cell lung cancer treated with stereotactic body radiotherapy. Radiomics features were extracted from the primary tumor and a 5-millimeter peritumoral ring on planning computed tomography and from the primary tumor on post-treatment computed tomography. Dosiomics features were derived from the treatment dose distribution. The cohort was randomly divided into training (70%) and test (30%) sets before pre-processing. After harmonization and normalization, principal component analysis reduced imaging feature dimensionality. Class-imbalance correction was restricted to training data. Five models combining pre-treatment radiomics, delta radiomics, dosiomics and clinical factors were evaluated using Cox regression and quadratic support vector machine classification.

**Results:** Test-set concordance scores for Models 1–5 were 0.68, 0.66, 0.65, 0.62 and 0.57, respectively. For two-year recurrence classification, corresponding test-set areas under the receiver operating characteristic curve were 0.83, 0.81, 0.80, 0.75, and 0.72. The fully integrated model achieved 79.3 percent sensitivity and 74.2 percent specificity.

**Conclusion:** Combining pre-treatment computed tomography radiomics with longitudinal tumor change, spatial dose information and clinical characteristics improved recurrence prediction. The integrated model showed the highest discrimination, supporting further validation for post-treatment risk assessment.

## 1. INTRODUCTION

Stereotactic body radiotherapy (SBRT) provides high rates of local tumor control for patients with early-stage non-small cell lung cancer (NSCLC). However, a clinically important minority develop local recurrence (LR), with reported rates of approximately 10–15% within 3–5 years [1–3]. Detecting recurrence during surveillance can be challenging. Serial computed tomography (CT) is central to follow-up, but the irradiated lung commonly develops treatment-related changes that can mimic recurrent tumor [4,5]. Radiation-induced lung injury and subsequent fibrosis may therefore obscure the distinction between expected post-SBRT changes and true local failure.

Fluorodeoxyglucose positron emission tomography (FDG-PET) or biopsy may be considered as alternatives, but both have limitations: inflammatory changes can cause FDG uptake and false-positive interpretations, whereas biopsy of previously irradiated lung may carry procedural risk [4–6]. Clinical characteristics such as histology also have limited ability to discriminate recurrence risk [7]. These limitations highlight the need to identify patients at increased risk of local failure earlier and to develop quantitative prognostic biomarkers from imaging obtained during routine treatment and follow-up.

Quantitative radiomic analysis can convert patterns observed on tumor lesions and surrounding tissue into descriptors of intensity, shape and texture. Prior NSCLC studies have reported associations between pre-treatment CT radiomics and outcomes after SBRT [8,9]. Further, longitudinal analysis offers an additional perspective by measuring the evolution of image phenotype between treatment planning and early follow-up. Jiao et al., for example, combined pre- and post-treatment CT radiomics in early-stage NSCLC, although their approach did not directly quantify feature-wise relative change using conventional delta-radiomic metrics [10].

The treatment plan provides another source of patient-specific information through dosiomics features. Dosiomics, defined here as the application of standard radiomic feature calculations to the three-dimensional radiation dose distribution, provides quantitative descriptors of the spatial pattern and heterogeneity of dose within a region of interest [11]. Unlike conventional summary dose metrics, which primarily describe the magnitude or volume of delivered dose, dosiomics features can characterize spatial variation and texture within the dose distribution.

Although dose-derived texture information has been investigated previously, its integration with longitudinal CT information remains limited [12–16]. In lung SBRT, baseline tumor phenotype, early imaging response and intra-tumoral dose patterns represent distinct aspects of the treatment course and may provide complementary information about subsequent local control.

We therefore evaluated local recurrence after SBRT by integrating these distinct information domains. Pre-treatment radiomics from the primary tumor and a 5-mm peritumoral region were combined with feature changes measured on early post-treatment CT, dosiomics descriptors of the delivered dose distribution and clinical characteristics. Five models were compared to determine whether longitudinal and dose-derived information improved prediction beyond baseline imaging and clinical data. Performance was assessed for both time-to-event LR and two-year LR classification.

## 2. MATERIALS AND METHODS

### 2.1 Patient Cohort

The cohort comprised 156 adults with de novo T1–T3N0 NSCLC (<6 cm) who received definitive SBRT alone at one of five University of Maryland hospital locations between January 1, 2015 and December 31, 2021. Eligible treatments consisted of four fractions of at least 12 Gy per fraction or five fractions of at least 10 Gy per fraction; patients were not excluded on the basis of baseline ECOG performance status. Post-treatment radiomics from this broader cohort have been evaluated separately in prior work (Allen et al., “Validation of an Integrated Clinical and CT Radiomics Model for Predicting Local Recurrence after SBRT in Early-Stage Non-Small Cell Lung Cancer,” International Journal of Radiation Oncology, Biology, Physics, under review). The present analysis focused on the 132 patients for whom both planning CT and post-treatment CT were available, enabling construction of pre-treatment, longitudinal (delta) and dose-derived features.

### 2.2 Study Design and Clinical Endpoints

The Institutional Review Board of the University of Maryland Baltimore (IRB No. HP-0084479) approved this retrospective investigation of imaging and treatment characteristics in lung tumors treated with radiotherapy. Study procedures were conducted in accordance with the ethical principles of the Declaration of Helsinki (2013 revision). The study was determined to be exempt under Category 4 by the IRB. Informed consent was not required.

### 2.3 Segmentation of regions of interest

For each patient, the planning CT and an early post-treatment CT served as the two imaging time points, with a mean interval of four months. The primary tumor gross tumor volume (GTV), defined in RayStation for treatment planning, served as the pre-treatment tumor region of interest [17]. On the follow-up CT, the corresponding tumor volume was delineated by two radiation oncologists. Representative tumor and dose regions are shown in Figure 1.

**Figure 1:**
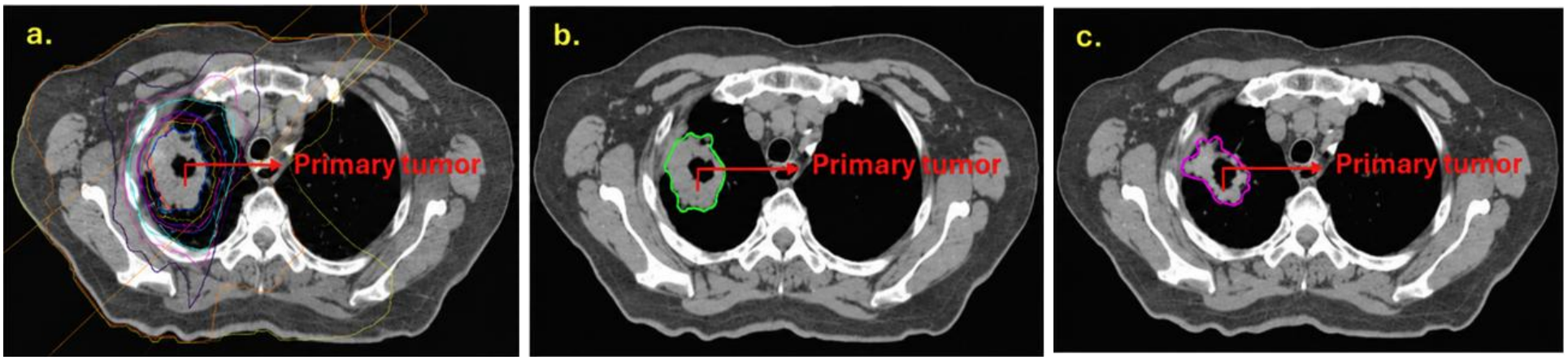
Representative figure showing the regions of interest delineated on the (a) dose-map, (b) planning CT and (c) post-treatment scan slices of a patient included in the cohort.

### 2.4 Clinical parameters and radiomics feature extraction

Four clinical characteristics were considered based on physician input: tumor location, maximum tumor diameter, ECOG performance status, and histology. A 5-mm peritumoral ring was generated around the planning-CT tumor volume in 3D Slicer (version 3.0.1). Using the PyRadiomics extension, features were extracted from the primary tumor and peritumoral ring on planning CT and from the primary tumor on post-treatment CT [10]. For each imaging region, 107 quantitative descriptors were available (Supplementary Table S1), comprising shape measures, first-order intensity statistics, and texture features based on gray-level co-occurrence, dependence, run-length, size-zone, and neighboring gray-tone difference matrices [18].

Dosiomics was defined as the application of standard radiomic feature calculations to the three-dimensional treatment dose distribution within the gross tumor volume. Using the same PyRadiomics platform, first-order and texture features were extracted from the dose maps to characterize the distribution and spatial heterogeneity of dose within the tumor. These features were intended to capture spatial information beyond conventional summary dose measures.

### 2.5 Radiomic feature harmonization and feature space dimensionality reduction

Prior to any data-dependent preprocessing or model development, the cohort was randomly partitioned into training (70%) and held-out test (30%) sets. All data-dependent pre-processing parameters were estimated exclusively from the training set and subsequently applied unchanged to the held-out test set. The test set was not used to estimate harmonization parameters, normalization statistics, principal component transformations, feature-selection criteria, class-imbalance correction, classifier selection or model parameters. To mitigate the variability in radiomics features associated with heterogeneous image acquisition parameters, Nested ComBat was applied independently to the pre-treatment radiomics, post-treatment radiomics and dosiomics feature matrices to correct for multiple acquisition-related batch effects [19,20]. For planning-CT radiomics and dosiomics, reconstruction kernel and pixel spacing were modeled as batch variables. Post-treatment CT harmonization additionally accounted for contrast enhancement, slice thickness, scanner manufacturer, reconstruction kernel and pixel spacing parameters (Supplementary Tables S2 and S3).

After harmonization, longitudinal change was calculated feature-by-feature for the primary tumor using the pre-treatment and post-treatment radiomic feature values:

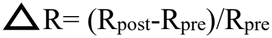

The resulting delta-radiomic features, as well as the pre-treatment tumor, peritumoral and dosiomics feature sets, were subsequently z-score normalized [21]. Principal component analysis (PCA) was then used to reduce the dimensionality of the pre-treatment primary-tumor and peritumoral radiomics, delta-radiomics, and dosiomics feature spaces [22]. Principal component analysis was fitted using the training data only. The resulting transformations were subsequently applied unchanged to the held-out test data.

These processing steps were implemented in Python 3.7 (Anaconda).

The following components were chosen from each information source: two PCs for pre-treatment primary-tumor radiomics, one PC for pre-treatment peritumoral radiomics, two PCs for delta radiomics and two PCs for dosiomics. These components, together with tumor location, maximum tumor dimension, ECOG status and histology, constituted the list of predictors.

Five models were specified to examine the contribution of the various predictor types. Model 5 contained clinical variables only. Model 4 added pre-treatment tumor and peritumoral radiomics components. Model 3 incorporated delta-radiomic components, whereas Model 2 combined pre-treatment radiomics with dosiomics components. Model 1 included all available domains: clinical variables, pre-treatment tumor and peritumoral radiomics, delta radiomics and dosiomics.

Given the limited number of local recurrence events, dimensionality reduction was used to constrain model complexity and avoid fitting models directly to the full high-dimensional radiomic feature sets. Nevertheless, because only 11 local recurrence events were observed, the resulting models remain susceptible to overfitting and were considered exploratory rather than definitive prognostic models.

### 2.6 Model training

#### a. Time-to-event local recurrence-free survival analysis-model training

Because of the marked class imbalance (11 recurrence events versus 121 non-events), the Synthetic Minority Over-Sampling Technique (SMOTE) was applied only to the training data and never applied to the held-out test [23].

Within the training data, univariate Cox regression was used to screen candidate predictors, with p<0.05 defining variables carried forward for model fitting. Predictors selected in the training set were then applied to the held-out test data. Imbalance correction and Cox regression analyses were performed in Python 3.7 (Anaconda) [24].

#### b. Two-year local recurrence binary classification analysis-model training

A separate analysis treated LR status at two years as a binary endpoint. Candidate machine-learning classifiers were compared in the MATLAB Classification Learner App and the best-performing classifier was retained [25]. Candidate classifiers were compared using five-fold cross-validation within the training set only. In each iteration, four folds were used for model fitting and the remaining fold for validation, with each fold serving once as the validation set. Mean cross-validation performance was used to select the final classifier. The held-out test set was not accessed during classifier selection or tuning and was evaluated only after the final model had been specified.

### 2.7 Model testing and evaluation

#### a. Time-to-event local recurrence survival analysis-model evaluation

The finalized Cox regression models were evaluated independently in the test set. For the time-to-event analysis, model discrimination was summarized with the concordance statistic (c-score).

#### b. Two-year local recurrence binary classification analysis-model evaluation

The finalized Quadratic SVM models were applied to the test set and performance for two-year LR classification was characterized by area under the receiver operating characteristic curve (AUC), sensitivity and specificity. To examine whether model-defined recurrence groups also differed in their observed survival experience, Kaplan-Meier curves were generated from the actual follow-up data and compared between groups. Survival analyses and Kaplan-Meier plots were performed in R [26].

Figure 2 summarizes the complete analysis, from region definition and feature extraction through dimensionality reduction, model construction and evaluation of time-to-event and two-year LR outcomes.

**Figure 2:**
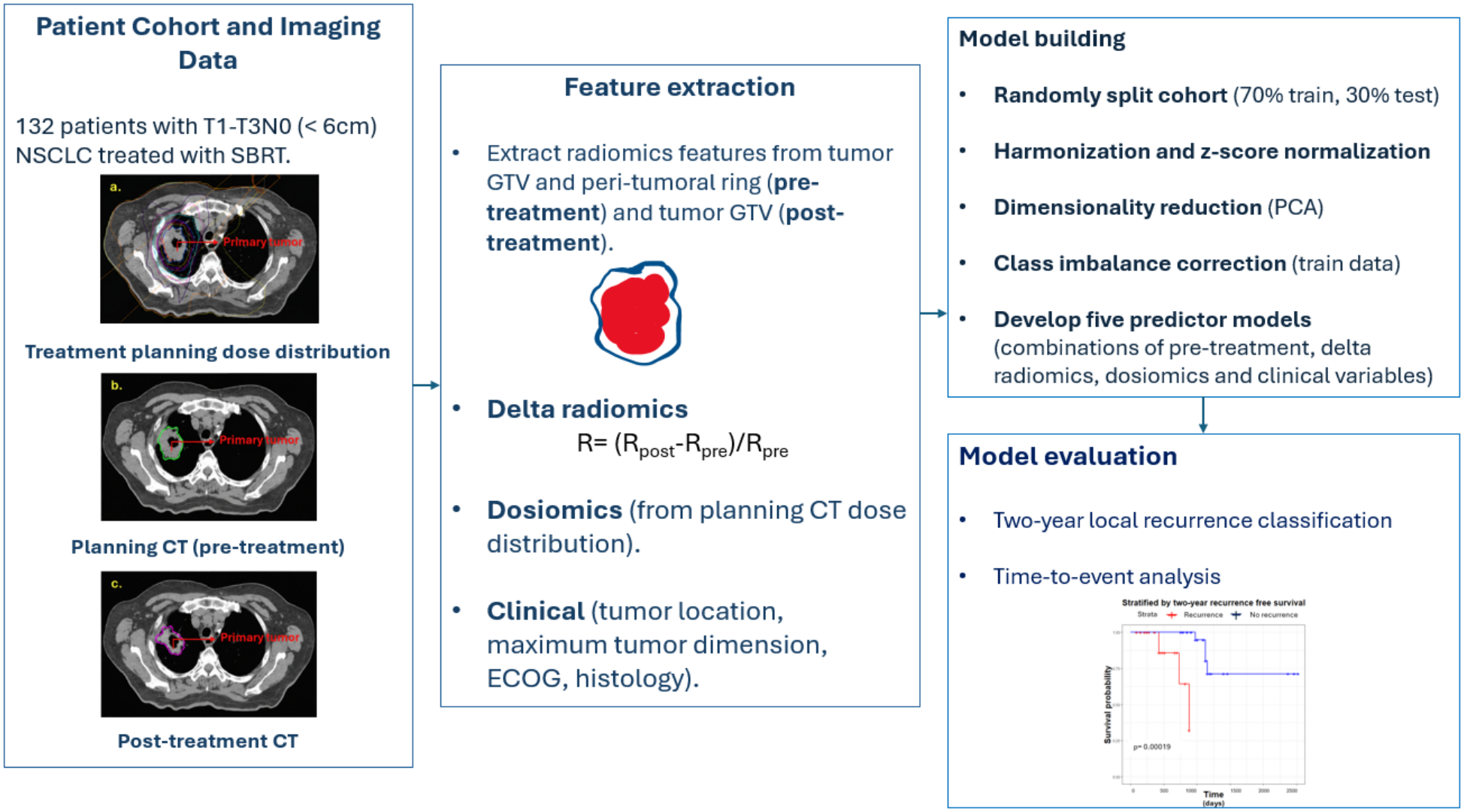
The workflow involving delineation of regions of interest, dosiomics and radiomics feature extraction, combining dosiomics, pre-treatment and delta radiomics and clinical information into a prognostic signature and performing time-to-survival event and binary classification analysis of local recurrence.

## 3. RESULTS

Table 1 summarizes discrimination for the five time-to-event models. The clinical-only model (Model 5) yielded the lowest test-set c-score (0.57 [0.50, 0.69]). Adding pre-treatment tumor and peritumoral radiomics increased the test c-score to 0.62 [0.54, 0.72] (Model 4). Models that additionally incorporated delta radiomics or dosiomics reached 0.65 [0.57, 0.74] (Model 3) and 0.66 [0.58, 0.77] (Model 2), respectively. The model containing all four information domains (Model 1) had the highest observed test c-score, 0.68 [0.61, 0.80]. Training c-scores followed the same ordering, ranging from 0.63 for the clinical-only model to 0.75 for the fully integrated model.

**Table 1:** Cox regression analysis results for models 1-5.

| **Model** | **Train (c-scores, 95% CI)** | **Test (c-scores, 95% CI)** |
|---|---|---|
| Model 1 (pre-treatment+ delta + dosiomics + clinical) | 0.75 [0.67, 0.78] | 0.68 [0.61, 0.80] |
| Model 2 (pre-treatment + dosiomics + clinical) | 0.73 [0.64, 0.76] | 0.66 [0.58, 0.77] |
| Model 3 (pre-treatment + delta + clinical) | 0.72 [0.63, 0.75] | 0.65 [0.57, 0.74] |
| Model 4 (pre-treatment+ clinical) | 0.69 [0.60, 0.73] | 0.62 [0.54, 0.72] |
| Model 5 (clinical) | 0.63 [0.55, 0.67] | 0.57 [0.50, 0.69] |

For the two-year LR classification (Table 2), test-set AUC increased from 0.72 for the clinical-only model to 0.75 after adding pre-treatment radiomics. Incorporating delta radiomics or dosiomics with baseline imaging and clinical variables produced AUCs of 0.80 and 0.81, respectively. Model 1, which included pre-treatment radiomics, delta radiomics, dosiomics and clinical factors, had the highest observed test AUC (0.83), with 79.3% sensitivity and 74.2% specificity.

**Table 2:** Two-year local recurrence classification results for models 1-5.

| **Model** | **Train [AUC, Sensitivity, Specificity]** | **Test [AUC, Sensitivity, Specificity]** |
|---|---|---|
| Model 1 (pre-treatment + delta + dosiomics + clinical) | [0.91, 92.4%, 87.4%] | [0.83, 79.3%, 74.2%] |
| Model 2 (pre-treatment + dosiomics + clinical) | [0.89, 88.5%, 85.5%] | [0.81, 77.4%, 71.3%] |
| Model 3 (pre-treatment + delta + clinical) | [0.88, 87.3%, 84.1%] | [0.80, 76.1%, 70.4%] |
| Model 4 (pre-treatment + clinical) | [0.83, 82.4%, 79.2%] | [0.75, 72.3%, 66.2%] |
| Model 5 (clinical) | [0.80, 79.3%, 76.1%] | [0.72, 68.4%, 64.1%] |

Kaplan-Meier analysis of the test cohort showed statistically significant survival separation for Model 1 (p=0.00048), Model 2 (p=0.0016), Model 3 (p=0.0034) and Model 4 (p=0.042), whereas clinical-only Model 5 did not significantly separate the groups (p=0.097) (Figure 3).

**Figure 3:**
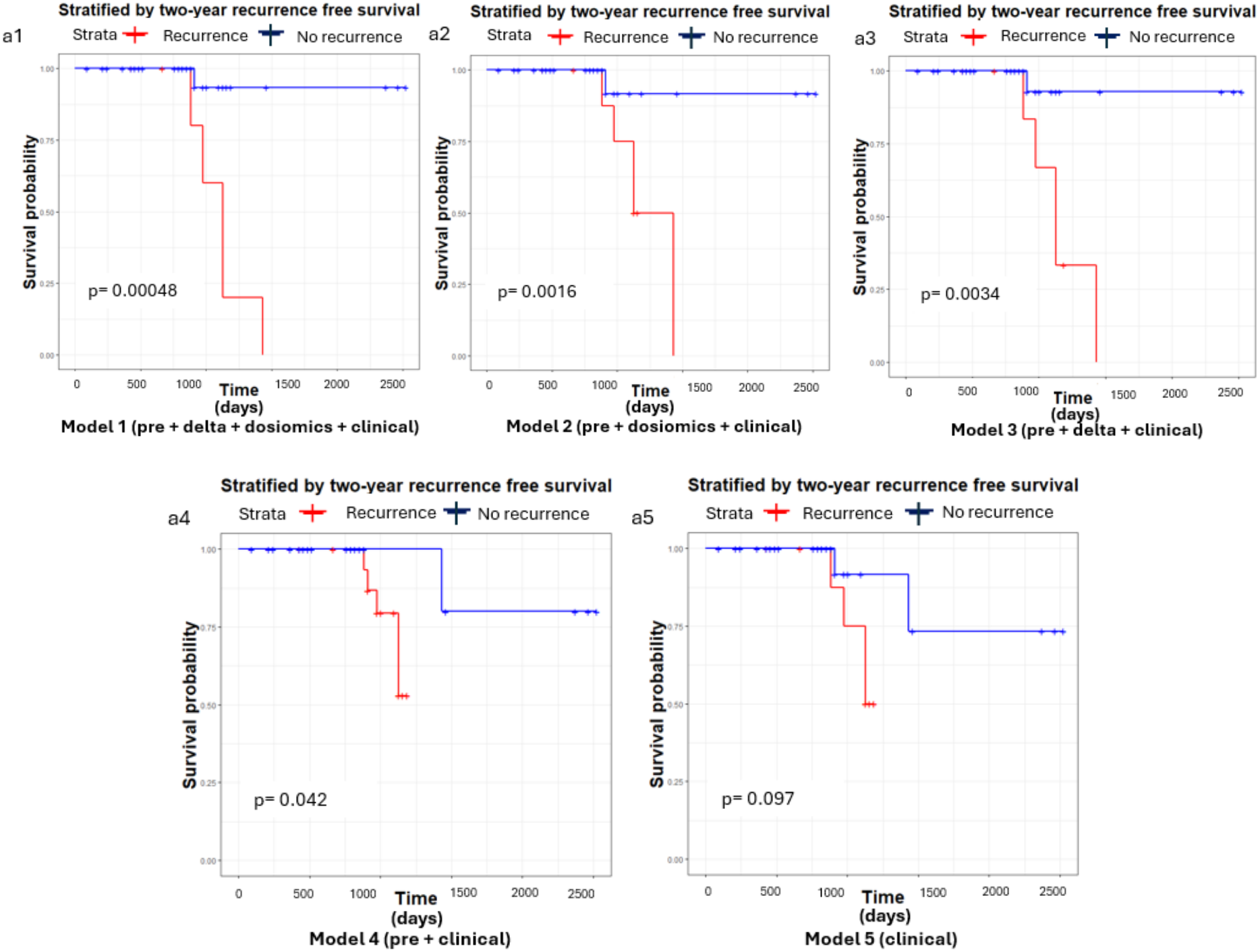
KM survival curves (a1-a5) stratified by two-year local recurrence classification results for models 1-5.

Across both evaluation strategies, the observed pattern was consistent: models incorporating quantitative imaging information discriminated LR better than the clinical-only model and the model combining baseline CT, longitudinal tumor change and dose-derived information showed the highest performance.

## 4. DISCUSSION

This study addresses a specific challenge of lung SBRT follow-up: local failure must be recognized against a background of substantial treatment-related change in the irradiated lung. Most radiomics investigations in this setting have concentrated on information available before treatment.

Bousabarah et al., for example, combined planning-CT radiomics with clinical and dosimetric variables to model outcomes after lung SBRT, while Sawayanagi et al. reported an imaging-derived radiomic factor associated with overall survival in early-stage NSCLC [27,28]. Such studies establish the prognostic potential of baseline CT, but they do not fully represent how the treated tumor evolves during early surveillance.

The present analysis was designed using several sources of information that may contribute to LR risk. Pre-treatment tumor radiomics describe the baseline lesion and the 5-mm peritumoral region provides information about tissue immediately adjacent to it. Delta radiomics then measures how the tumor phenotype changes between planning and early follow-up CT, a period during which both tumor response and radiation-related effects are developing [13,14,29]. Dosiomics describes the spatial organization of radiation dose within the target region [30–34]. This study also extends our prior NSCLC work evaluating post-treatment tumor and peritumoral radiomics (Allen et al., under review) by investigating whether pre-treatment, longitudinal and dose-derived information can be considered together for LR prediction.

Comparison of the models showed that clinical factors alone provided the lowest discrimination. Adding pre-treatment radiomics improved both the c-score and two-year AUC, indicating that quantitative baseline CT provided prognostic information beyond the selected clinical variables. Further gains were observed when either delta radiomics or dosiomics was added. The fully integrated model had the highest observed test performance (c-score 0.68 [0.61–0.80]; AUC 0.83, sensitivity 79.3%, specificity 74.2%). Although these findings should be interpreted cautiously given the limited number of LR events, they support the premise that longitudinal imaging and dose characteristics provide information beyond pre-treatment imaging alone.

The potential value of delta radiomics in this setting is tied to the biology and imaging appearance of the post-SBRT lung. A feature measured only at baseline cannot reflect subsequent tumor shrinkage, altered internal heterogeneity or evolving treatment-related change. Conversely, a follow-up measurement alone does not quantify the magnitude or direction of change from the pre-treatment state. Delta features explicitly encode this temporal evolution. Dosiomics descriptors complement this information by characterizing heterogeneity in the treatment delivered to the tumor. Reports in other disease sites have likewise explored longitudinal radiomics and dose texture as prognostic markers [13,14,31,34,35], but the present results specifically suggest that their combination may be useful for assessing local control after lung SBRT.

Technical variability is an important consideration when radiomics information is derived from routine clinical CT. In this cohort, planning and follow-up scans varied in acquisition and reconstruction characteristics known to influence image-derived feature values [9,35,36]. Reconstruction kernel differences alone have been reported to substantially alter radiomic measurements in NSCLC [37]. We therefore harmonized the pre-treatment, post-treatment and dose-derived feature sets separately, using acquisition parameters relevant to each dataset as batch variables. This design was intended to reduce scanner- and protocol-related variation before longitudinal changes and multivariable imaging signatures were evaluated.

Several limitations should be considered during the interpretation of these findings. The cohort included 132 patients but only 11 LR events, increasing uncertainty around model estimates and the possibility of overfitting. SMOTE was therefore restricted to the training data to address class imbalance during model development. Dimensionality reduction was used to limit the number of imaging-derived predictors and all model development was confined to the training set. Nevertheless, the limited number of events remains an important limitation and the reported performance should be regarded as exploratory, pending validation in larger independent cohorts. In addition, post-treatment computed tomography was obtained approximately two to six months after stereotactic body radiotherapy rather than at a uniform time point. This variability is particularly relevant to delta radiomics because radiomic changes may reflect not only tumor response but also the evolving temporal appearance of radiation-related lung injury. Imaging interval was not included as a model covariate and a time-stratified sensitivity analysis was not performed. Consequently, some of the observed longitudinal feature variation may be attributable to differences in follow-up timing rather than biological response alone. Future studies using standardized imaging intervals or explicitly incorporating imaging time into longitudinal models are warranted.

The retrospective, single-institution design may also limit generalizability. Confirmation in larger, prospective, multi-institutional cohorts using standardized acquisition and IBSI-compliant radiomics procedures will be important before clinical application. Future work could also evaluate whether molecular or genomic information adds biologically interpretable information to the imaging and dose-derived predictors.

Taken together, the results suggest that LR risk after SBRT is better represented by the treatment trajectory than by clinical characteristics alone. Baseline CT characterizes the tumor and its immediate environment before irradiation, serial CT captures how the lesion changes over time, and the dose distribution characterizes the spatial pattern of treatment delivery. Performance was highest when these sources were analyzed jointly. This multimodal framework provides a basis for further investigation of imaging-based risk assessment after SBRT. Prospective, multi-institutional evaluation is needed to determine whether models integrating tumor evolution and treatment delivery can improve quantitative risk assessment during surveillance.

## Data Availability

All data produced in the present study are available upon reasonable request to the authors

## CRediT authorship contribution statement

**Apurva Singh:** Methodology, Data curation, Writing – original draft, Writing – review & editing. **Alexander J. Allen:** Data curation, Writing – review & editing. **Yufeng Cao:** Methodology, Writing – review & editing. **Muhammad A. Hamza:** Data curation, Writing – review & editing. **Sang-Bo Oh:** Writing – review & editing. **Sarayu Valluri:** Data curation, Writing – review & editing. **Hua-Ren R. Cherng:** Data curation, Writing – review & editing. **James W. Assif:** Data curation, Writing – review & editing. **Zaker H. Rana:** Supervision, Writing – review & editing. **Lei Ren:** Methodology, Supervision, Writing – review & editing.

