## Supplementary material for "Predicting local recurrence after SBRT in patients with early-stage non-small cell lung cancer using pre-treatment radiomics, delta radiomics and dosiomics"

**Table S1**: A list of the radiomic features (107) extracted using PyRadiomics. The column headings indicate the family to which the list of features belongs to.

| **Shape** | **FirstOrder** | **GLCM** | **GLDM** | **GLRLM** | **GLSZM** | **NGTDM** |
| --- | --- | --- | --- | --- | --- | --- |
| Elongation | 10Percentile | Autocorrelation | Dependence  Entropy | GrayLevelNon  Uniformity | GrayLevelNonUniformity | Busyness |
| Flatness | 90Percentile | Cluster  Prominence | Dependence  NonUniformity | GrayLevelNon  Uniformity  Normalized | GrayLevelNonUniformity  Normalized | Coarseness |
| LeastAxis  Length | Energy | ClusterShade | Dependence  NonUniformity  Normalized | HighGrayLevel  RunEmphasis | GrayLevel  Variance | Complexity |
| MajorAxis  Length | Entropy | Cluster  Tendency | Dependence  Variance | LongRun  Emphasis | HighGrayLevelZone  Emphasis | Contrast |
| Maximum2D  Diameter  Column | InterQuartileRange | Contrast | HighGrayLevel  Emphasis | LongRunHigh  GrayLevel  Emphasis | LargeArea  Emphasis | Strength |
| Maximum2D  Diameter  Row | Kurtosis | Correlation | Large  Dependence  Emphasis | LongRunLow  GrayLevelRun  Emphasis | LargeArea  HighGrayLevelEmphasis |  |
| Maximum2D  Diameter  Slice | Maximum | Difference  Average | Large  Dependence  HighGrayLevel  Emphasis | LowGrayLevel  RunEmphasis | LargeAreaLowGrayLevel  Emphasis |  |
| Maximum3D  Diameter | Mean  Absolute  Deviation | Difference  Entropy | Large  Dependence  LowGrayLevel  Emphasis | RunEntropy | LowGrayLevelZone  Emphasis |  |
| Mesh  Volume | Mean | Difference  Variance | LowGrayLevel  Emphasis | RunLengthNon  Uniformity | SizeZoneNonUniformity |  |
| MinorAxis  length | Median | Id | Small  Dependence  Emphasis | RunLengthNon  Uniformity  Normalized | SizeZoneNonUniformity  Normalized |  |
| Sphericity | Minimum | Idm | Small  Dependence  HighGray  LevelEmphasis | RunPercentage | SmallArea  Emphasis |  |
| Surface  Area | Range | Idmn | Small  Dependence  LowGrayLevel  Emphasis | RunVariance | SmallArea  HighGrayLevelEmphasis |  |
| Surface  Volume  Ratio | RobustMean  Absolute  Deviation | Idn |  | ShortRun  Emphasis | SmallAreaLowGrayLevel  Emphasis |  |
| Voxel  Volume | RootMean  Squared | Imc1 |  | ShortRunHigh  GrayLevel  Emphasis | ZoneEntropy |  |
|  | Skewness | Imc2 |  | ShortRunLow  GrayLevel  Emphasis | Zone  Percentage |  |
|  | TotalEnergy | Inverse  Variance |  |  | ZoneVariance |  |
|  | Uniformity | JointAverage |  |  |  |  |
|  | Variance | JointEnergy |  |  |  |  |
|  |  | MCC |  |  |  |  |
|  |  | Maximum  Probability |  |  |  |  |
|  |  | SumAverage |  |  |  |  |
|  |  | SumEntropy |  |  |  |  |
|  |  | SumSquares |  |  |  |  |

**Table S2.** Batch effects introduced by image acquisition parameters in the planning CT scans of the cohort (n=132).

| **Batch effect** | **Category** | **Number of patients**  **(n=132)** |
| --- | --- | --- |
| Reconstruction kernel | Smooth (Philips- B)  Sharp (Philips- C) | 69 (52.23%)  63 (47.77%) |
| Pixel spacing | Low pixel spacing (≤ 1.17 mm)  High pixel spacing (> 1.17 mm) | 72 (54.54%)  60 (45.46%) |

**Table S3.** Batch effects introduced by image acquisition parameters in the post-treatment scans of the cohort (n=132).

| **Batch effect** | **Category** | **Number of patients**  **(n=132)** |
| --- | --- | --- |
| Contrast enhancement | Contrast-enhanced  Non-contrast-enhanced | 13 (9.84%)  119 (90.16%) |
| Reconstruction kernel | Smooth (*Toshiba/Canon*- FC17, FC19;  *Siemens*- I31f, Bv36f, Br40d, B31s, B41s;  *GE*- STANDARD, SOFT)  Sharp (*Toshiba/Canon*- FC52, FC86;  *Philips*- IMR1, YA, YB, L;  *Siemens*- I70f, Br59f, B50f, B80s;  *GE*- LUNG | 102 (77.28%)  30 (22.72%) |
| Pixel spacing | Low pixel spacing (≤ 0.7 mm)  High pixel spacing (> 0.7 mm) | 71 (53.78%)  61 (46.22%) |
| Slice thickness | Thin slice (≤ 2 mm)  Thick slice (> 2mm) | 10 (7.85%)  122 (92.42%) |
| Manufacturer | Toshiba/Canon  Philips  Siemens  GE | 8 (6.06%)  6 (4.54%)  32 (24.24%)  86 (65.16%) |
